# Genome-wide phasing in routine diagnostic samples using long-read sequencing

**DOI:** 10.64898/2026.12.08.26369809

**Authors:** Neblina Sikta, Sebastian Hollizeck, Simone M. Rowley, Danielle Sewell, Zornitza Stark, Simon Sadedin, Sebastian Lunke

## Abstract

Accurate haplotype phasing is critical for clinical variant interpretation, particularly *cis/trans* resolution in recessive Mendelian disease. Long-read sequencing enables direct haplotype reconstruction, but its performance across clinically relevant regions is not well characterised.

Phasing accuracy was evaluated by nanopore whole genome sequencing of HG002 (NA24385) against Genome in a Bottle (GIAB) high-confidence phased variants, using pairwise and per-variant metrics. Accuracy was further assessed using trio-based truth sets beyond GIAB high-confidence benchmark regions in 10 clinical samples in addition to HG002. Phasing completeness was determined across autosomes, clinically relevant genes, and ClinVar (likely) pathogenic variants, in 21 GIAB replicates and 34 clinical samples. The impact of sequencing characteristics and heterozygosity was examined. Per-variant and pairwise accuracies were 99% and 97% in HG002, and 98% and 96% in clinical samples. Median phased autosomal coverage was 81% (GIAB) and 86% (clinical samples), with comparable completeness across clinically relevant genes. Completeness correlated with read length N50 and heterozygosity.

In summary, while it is not a full replacement for trio sequencing, nanopore long-read sequencing provides accurate, contiguous phasing across most clinically relevant regions. Substantial phasing is achievable with standard laboratory protocols, supporting integration into routine clinical genomic workflows.

## Introduction

Variant phasing is critical to accurate clinical genomic interpretation, including for the diagnosis of recessive disorders (e.g. identification of compound heterozygous variants), interpretation of complex alleles, assessment of variant pathogenicity, and phasing of putative reversion variants (1). Despite its importance, phasing is not routinely incorporated into clinical sequencing workflows, largely due to technical limitations of prevailing short-read sequencing approaches which struggle to resolve haplotype-specific sequences accurately in many genomic regions (2). Long-read sequencing platforms, such as Oxford Nanopore Technologies (ONT), promise to overcome many of these challenges by generating reads that span large genomic intervals, enabling direct phasing of multiple heterozygous variants and improved resolution of complex genomic regions (3, 4).

Unlike short-read approaches, which frequently rely on statistical inference or familial information for phasing, long-read sequencing can directly determine haplotypes from individual sequencing reads (5, 6). Its scalability and genome-wide applicability make it a promising platform for incorporating phase information into clinical genomics workflows, particularly for rare, *de novo*, and structurally complex variants (7).

Recent improvements in ONT read accuracy and yields, along with consequent reductions in cost, have enhanced its applicability for clinical genomics. However, the extent to which ONT data can reliably support haplotype phasing across the genome, and specifically within clinically actionable regions, remains incompletely defined.

Factors such as sequencing depth, read length, and genomic context may influence both the completeness and accuracy of phasing (3, 8, 9). In particular, ultra-long sequencing reads have been shown to substantially increase phase block contiguity and improve haplotype reconstruction compared with standard long-read datasets (5). However, routine clinical diagnostic laboratory processes may not feasibly allow for specialised wet-lab procedures suggested to achieve contiguous haplotype reconstruction (5, 10).

In this study, we evaluate the performance of ONT long-read sequencing-based haplotype phasing with a focus on routine clinical practice of a diagnostic laboratory. We assess genome-wide phase-ability and accuracy, investigate factors influencing phasing performance, and examine the extent to which known clinically significant genes and variants can be phased. Our findings provide a feasibility assessment for integrating long-read phasing into routine clinical genomic analysis.

## Methods

### Study Design Overview

This study evaluated the performance of long-read sequencing for haplotype phasing across the whole autosomal genome and in clinically relevant genomic regions. We assessed (i) genome-wide phasing accuracy using validated truth sets, (ii) completeness of phasing across the whole autosomal genome and clinically important gene sets, (iii) factors influencing phasing performance, and (iv) phasing of clinically annotated pathogenic and likely pathogenic variants.

### Samples and Sequencing

21 replicate sequencing datasets from six Genome in a Bottle (GIAB) samples (13) and 34 clinical samples were generated using Oxford Nanopore Technologies (ONT) long-read sequencing. Clinical samples were sequenced during validation of nanopore whole-genome sequencing in our accredited diagnostic laboratory. Genomic DNA was sheared to 10kb using g-Tubes (Covaris) or a FastPrep96 homogeniser (MP Biomedicals). Library preparation of the GIAB samples was performed using three different methods: (1) Ligation sequencing using the SQK-LSK114 kit, (2) Native Barcoding using the SQK-NBD114.24 kit, and (3) a modified High-Throughput Barcoding method utilizing the SQK-NBD114.24 kit, in which libraries are barcoded but kept separate throughout the prep (not pooled together mid-prep). PCA of sequencing and phasing metrics showed no library preparation-associated clustering; therefore, samples were not differentiated by library preparation in subsequent analyses (Supplementary Figure 1). Library preparation of the clinical samples was performed using the SQK-LSK114 kit following the manufacturer’s instructions. Sequencing was performed using a PromethION24 to achieve 120Gb bases/sample (30x coverage).

### Read Alignment and Variant Calling

Basecalling was performed using Dorado (ONT, version 4.2.0 and 5.2.0 basecalling models). Reads were aligned to the GRCh38 reference genome using Minimap2 (ONT, v2.28, map-ont preset) (14). Variant calling was performed using Clair3 (v1.0.7) (15), generating a set of single-nucleotide variants (SNVs) and small insertions/deletions (indels).

### Phasing

Phasing was performed using LongPhase (v2.0.1) (5) in both SNV-only and SNV plus methylation-assisted phasing mode. Preliminary comparisons indicated that inclusion of methylation information reduced both the number of phased variants and phasing accuracy in our dataset. Consequently, standard LongPhase phasing using only SNV was used for all downstream analyses presented in this study.

For benchmarking against the truth set, phase blocks were defined based on contiguous segments of phased heterozygous variants, enabling direct comparison of variant-level haplotype relationships. In parallel, phase blocks were reconstructed from read-level haplotype information in the BAM file to assess phasing contiguity across the genome and within target regions.

### Benchmarking Against Truth Set

Phasing accuracy was assessed using the Genome in a Bottle (GIAB) sample HG002 (NA24385) benchmark variant set (v4.2.1) (16) referenced to the GRCh38 assembly. Only heterozygous variants that our five replicates shared with the GIAB benchmark VCF were included in the analysis.

Phasing performance was assessed using two complementary approaches. **Per-variant phasing accuracy (Method 1)** was estimated using an anchor-based block-level approach. Within each phase block, the first heterozygous variant was designated as the anchor, and all remaining variants were classified according to whether their phase relationship with the anchor matched that in the truth set.

Only phase blocks containing ≥2 variants were included, and only adjacent shared variants that formed part of the same continuous phased segment in both truth and replicate datasets were evaluated. Because haplotype labels can be globally inverted without affecting relative phasing, variants were separated into two groups based on agreement or inversion of phase relationships relative to the anchor. The larger group was considered correctly phased, and per-variant accuracy was calculated as the proportion of correctly phased variants among all evaluable variants.

**Pairwise phasing accuracy** was calculated by comparing the relative phase of all possible variant pairs within the shared phase blocks between truth and replicate datasets. A variant pair was considered correctly phased if its relative phase relationship matched between replicate and truth set, irrespective of global haplotype orientation. For example, if a pair was phased as 0|1 and 1|0 in truth and as 1|0 and 0|1 in replicate, it was considered concordant because the relative phase relationship was preserved. Overall, pairwise accuracy was calculated as the number of correctly phased pairs divided by the total number of evaluable pairs.

### Trio-phasing HG002 and Clinical samples to evaluate phasing

To enable assessment beyond GIAB high-confidence benchmark regions, we generated independent truth sets, including a GIAB HG002 sample that was sequenced, processed, and trio-phased in-house. Ten representative clinical samples were also included to confirm that observed performance generalized to routine laboratory specimens and was not specific to GIAB-derived data.

Trio-phased, haplotype-resolved truth sets were constructed using WhatsHap (v2.8) (6). Each replicate dataset was independently phased using LongPhase, and phasing performance was assessed by benchmarking the inferred haplotypes against the WhatsHap-derived truth sets using the two complementary methods described above.

### Genome-wide phasing

Genome-wide phasing was quantified as the proportion of the autosomal genome covered by phase blocks. We considered only autosomes because sex chromosomes differ in copy number and mode of inheritance between individuals which can introduce systematic bias and reduce comparability of genome-wide phase block metrics across samples. Phase blocks were reconstructed from BAM files using phase set (PS) tags, with each block defined by grouping reads sharing the same PS tag and assigning block boundaries based on the minimum and maximum alignment positions of reads within each group. The fraction of autosomal genomic bases overlapped by at least one phase block was then calculated for each sample.

### Phasing Clinically Relevant Genes

To assess the clinical utility of long-read phasing, we calculated the proportion of clinically relevant genes phased in our data, defined as **phase completeness**. Gene panels for Mendelian disease (Mendeliome v1.3795) and secondary findings reporting (Incidentalome v0.370) were obtained from PanelApp Australia (11). All genes, including genes with definitive clinical evidence (green genes) and candidate genes (amber genes) were considered. Gene annotations were harmonized using GENCODE v49 (17) to derive GRCh38 genomic coordinates, and only autosomal genes were retained. These genomic intervals were used to quantify phasing across clinically relevant genes, including the proportion of each gene encompassed by phase blocks. Phase completeness was calculated as the fraction of target-region bases overlapped by read-derived phase blocks, where phase blocks were defined by groups of reads sharing the same phase set (PS) tag.

Because phase completeness measures the amount of phased sequence but not haplotype continuity, we defined phase contiguity as a complementary metric. Phase contiguity was calculated as the length-weighted fraction of each gene covered by its largest phase block, accounting for fragmentation of phased regions across multiple blocks. The relationship between phase completeness and phase contiguity was assessed using Pearson correlation to determine whether completeness adequately reflected overall phasing performance. Due to the simplicity of interpreting phase completeness, we used it as a primary outcome measure, given it showed a strong positive relationship with phase contiguity (Figure 2).

### Factors Affecting Phasing Performance

To evaluate how sequencing and variant characteristics influence phase completeness of clinically relevant genes, we quantified coverage depth, fragment length, read length N50, and heterozygosity for each sample. Read length metrics were calculated from reads aligned to the targeted regions.

To assess relationships among predictors and evaluate potential collinearity, pairwise Pearson correlation coefficients were calculated. Principal component analysis (PCA) was performed on standardized predictor variables to characterize the correlation structure among sequencing and variant features. Univariate associations between each predictor and phase completeness were assessed using Pearson correlation coefficients. Multivariate linear regression was then used to estimate the independent contribution of sequencing and variant characteristics to phase completeness.

### ClinVar Variant Analysis

To assess how well we can phase regions with known disease-causing variants, pathogenic and likely pathogenic variant positions were obtained from ClinVar [clinvar_20260114] (18). Read-derived phase blocks were identified from BAM files using phase set (PS) tags, with block boundaries defined by the minimum and maximum alignment positions of reads sharing the same PS tag. A variant was considered phased if a variant position overlapped with a phase block. The proportion of phased variants was calculated as the proportion of variants whose position overlapped with a phase block for each sample.

To evaluate the ability to phase multiple variants within genes associated with recessive disease, genes containing at least two ClinVar pathogenic or likely pathogenic variants were identified. For these genes, we calculated the probability that a pair of variants could be phased relative to one another, defined as both variant positions overlapping with the same phase block and therefore resolvable as occurring on the same or opposite haplotypes.

### Statistical Analysis

All statistical analyses were performed in Python. Mean values were used to report phasing accuracy. Median values and interquartile ranges were used to summarise the distribution of phase completeness and probability of phasing ClinVar variants.

Univariate correlations were calculated using Pearson correlation coefficient. Multivariable linear regression models were fitted using ordinary least squares (OLS) regression to evaluate the association between phase completeness and sequencing and variant characteristics, while adjusting for potential confounding variables.

Regression coefficients and P values were reported where appropriate, with statistical significance defined as P < 0.05.

## Results

### Genome-wide Phasing Accuracy

Using the Genome in a Bottle HG002 benchmark dataset, we evaluated the accuracy of phased variants. Approximately 73% of heterozygous variants were phase-able, with a per-variant phasing accuracy of ∼99% (min: 98.0, max:99.0%) and pairwise accuracy of ∼97% (min: 96.1, max: 98.3%) (Supplementary Table 1 & Supplementary Table 2). However, the published HG002 truth set is limited to high-confidence regions, excluding ∼8% of GRCh38, which could potentially exclude ∼400 clinically relevant genes curated from PanelApp Australia (11). To assess performance in these regions, we generated an additional pedigree-derived truth set by phasing HG002 and its parents, together with 10 clinical trios, using short-read data. Performance remained high, with HG002 achieving ∼98% (min: 97.3%, max: 98.1%) per-variant and ∼96% (min: 94.8%, max: 96.6%) pairwise accuracy, while clinical samples achieved ∼98% (min:95.9%, max: 98.4%) per-variant and ∼96% (min: 91.0%, max: 97.0%) pairwise accuracy (Supplementary Table 1 & Supplementary Table 2). Approximately 69% of heterozygous variants were phase-able in clinical samples.

### Genome-wide phase completeness

While phasing accuracy reflects the correctness of haplotype assignment it does not indicate how much of the genome can be phased. We therefore quantified phase completeness across the autosomal genome. We saw that for GIAB samples we can phase a median of ∼81% of the genome, while with clinical samples we were able to phase ∼86% (Figure 1 and Supplementary Table 3). The longer phase block lengths observed in clinical samples (Supplementary Figure 2 & Supplementary Figure 3) may partly explain the increased phase completeness, as longer haplotype spans enable a greater proportion of genomic regions to be encompassed within phase blocks. We also observed more variability in the proportion of clinically relevant genes phased in clinical samples (Supplementary Table 4).

**Figure 1.**
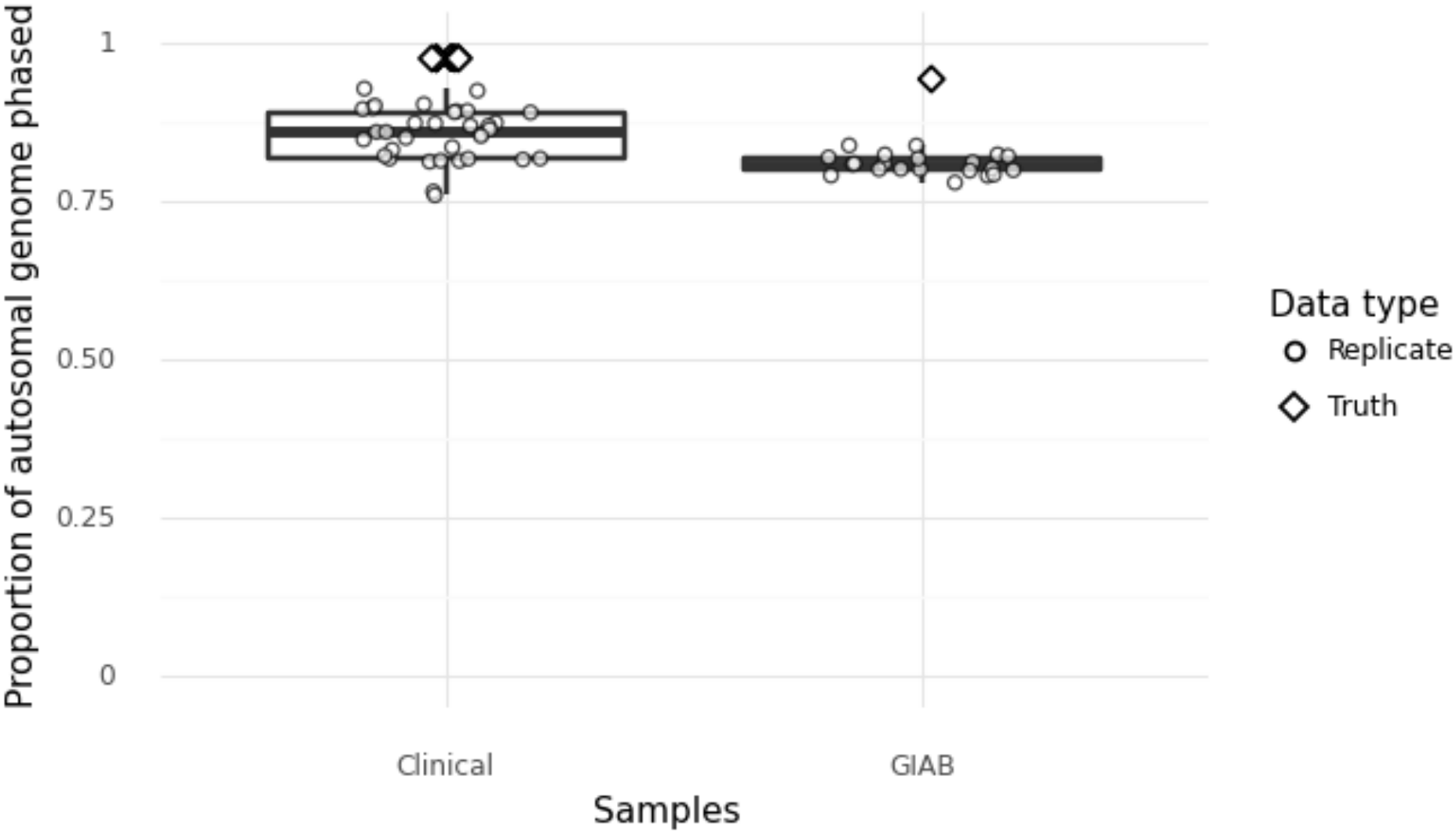
Proportion of the autosomal genome covered by haplotype blocks across GIAB and clinical samples. Box plots show the distribution of the proportion of the autosomal genome (chromosomes 1–22) covered by haplotype blocks across 21 replicates from six unique Genome in a Bottle (GIAB) samples and 34 unique clinical samples. Each point represents an individual sample, with diamonds denoting truth samples and dots denoting replicate samples. Boxes represent the interquartile range, with the centre line indicating the median; whiskers extend to the most extreme observations within 1.5 × IQR. The dataset includes 10 trio-phased clinical truth samples and one HG002 benchmark truth sample. In GIAB samples we can phase a median of ∼81% of the genome, while with clinical samples we were able to phase ∼86% of the autosomal genome. Summary statistics are provided in Supplementary Table 3.

### Evaluation of phasing in Clinically Relevant Genes

While the general phase-ability of the genome is important, we were specifically interested in clinically relevant genes. We evaluated the phasing performance of 4733 autosomal genes with clinical relevance (Mendeliome v.1.3795 and Incidentalome v.0.370 gene panels from PanelApp AUS). Across GIAB and clinical cohorts, phase completeness and phase contiguity were strongly positively associated for clinically relevant genes (Figure 2), indicating samples with higher proportions of phased genes also tended to exhibit more contiguous phasing within genes. Although phase completeness and phase contiguity capture distinct aspects of phasing performance, their strong concordance supported the use of phase completeness as the primary metric for subsequent analysis.

**Figure 2.**
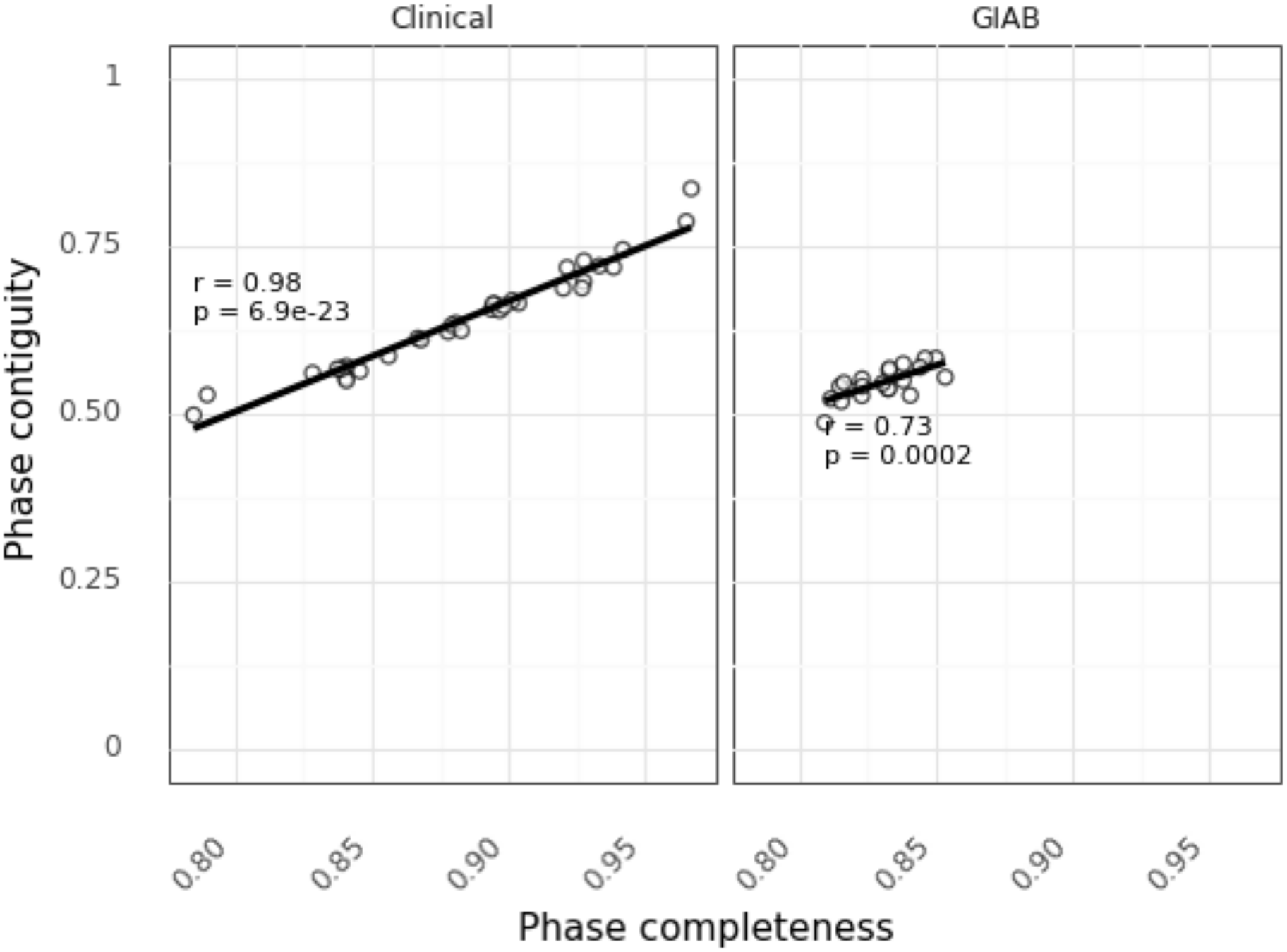
Association between phase contiguity and phase completeness in clinically relevant genes. Scatter plots show the relationship between phase contiguity and phase completeness across 21 replicates from six unique Genome in a Bottle (GIAB) samples and 34 unique clinical samples. Phase completeness was defined as the proportion of clinically relevant gene sequence covered by haplotype blocks, and phase contiguity as the length-weighted fraction of each gene covered by its largest haplotype block. Each data point represents an individual sample. The solid line indicates the linear regression fit. Pearson correlation analysis demonstrated a significant positive association between phase contiguity and phase completeness in clinical samples (r = 0.98, p < 0.001) and GIAB samples (r = 0.73, p < 0.001).

The distribution of phased regions was like the observed genome-wide phasing (Figure 1 & Figure 3). The median phase completeness was higher across both cohorts (GIAB: ∼83%; clinical ∼ 89%) (Supplementary Table 4). Like genome-wide phasing, we see more variability in the clinical samples.

**Figure 3.**
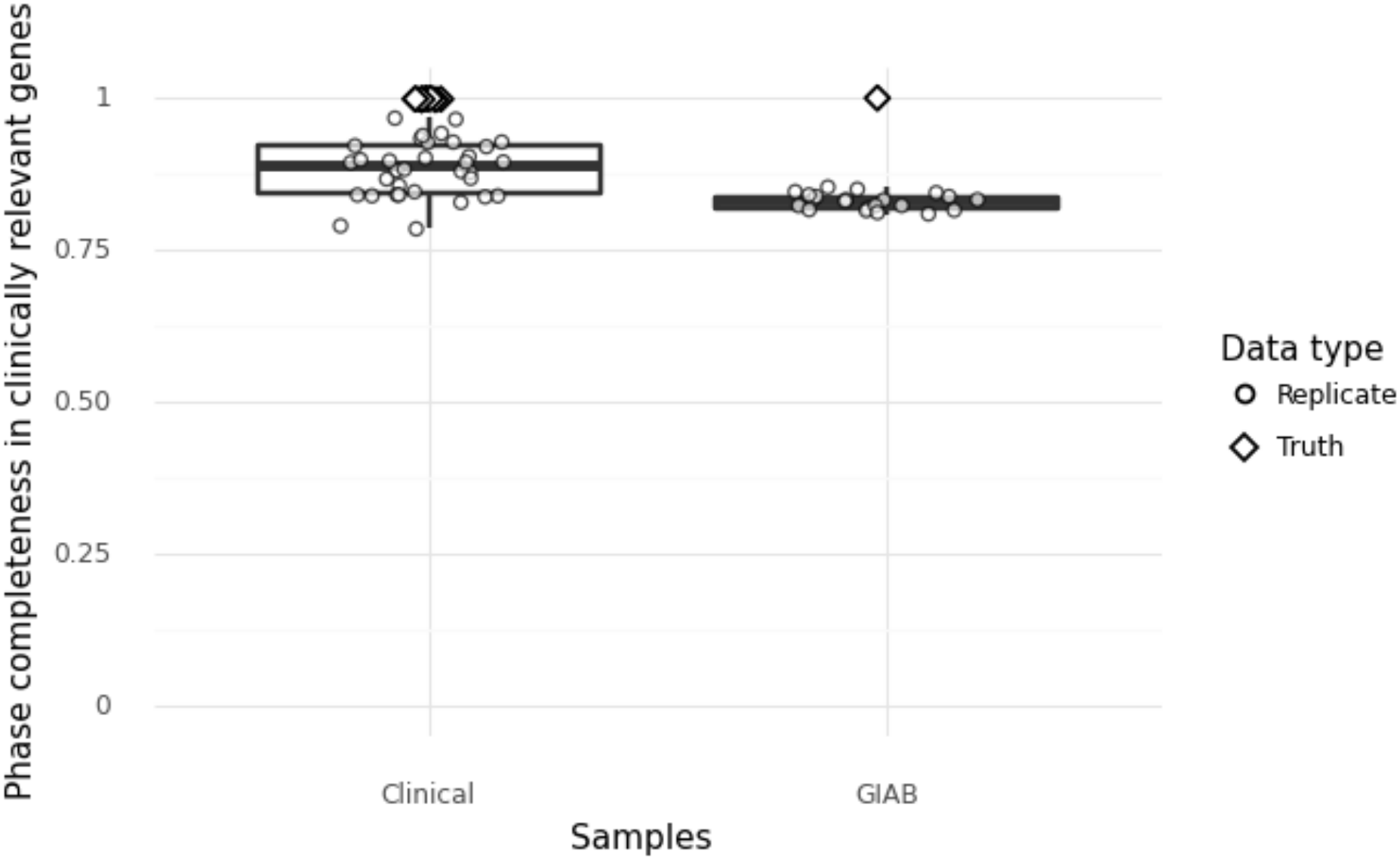
Phase completeness in clinically relevant genes. Box plots show the distribution of phase completeness across 4733 autosomal clinically relevant genes from the Mendeliome and Incidentalome gene panels from PanelApp Australia evaluated in 21 Genome in a Bottle (GIAB) replicates and 34 clinical samples. Each point represents an individual sample, with diamonds denoting truth samples and dots denoting replicate samples. Boxes represent the interquartile range, with the centre line indicating the median; whiskers extend to the most extreme observations within 1.5 × IQR. The dataset includes 10 trio-phased clinical truth samples and one HG002 benchmark truth sample. The median phase completeness was ∼83% in GIAB samples and ∼89% in clinical samples. Summary statistics are provided in Supplementary Table 4.

Noticeably, the proportion of autosomal genomes phased in GIAB benchmark data was lower than the proportion of autosomal genomes phased in our trio-phased clinical samples (Figure 1). This is likely caused by the above-described exclusion of “low confidence” regions. For clinically relevant genes, both the clinical truth and GIAB benchmark truth sets were 100% phased.

### Factors Influencing Phasing

We assessed the effects of sequencing and variant characteristics on phase completeness of clinically relevant genes across clinical and GIAB datasets (Figure 4). Pairwise correlation analysis demonstrated collinearity among sequencing metrics, with read length N50 showing moderate correlation with median coverage and fragment size. Heterozygosity was mostly independent but showed a weak correlation with read length N50 (Supplementary Figure 4). PCA identified three major axes explaining 87.1% of total variance (Supplementary Table 7), with N50, coverage, and fragment length contributing primarily to PC1, and heterozygosity defining a separate axis (PC2).

**Figure 4.**
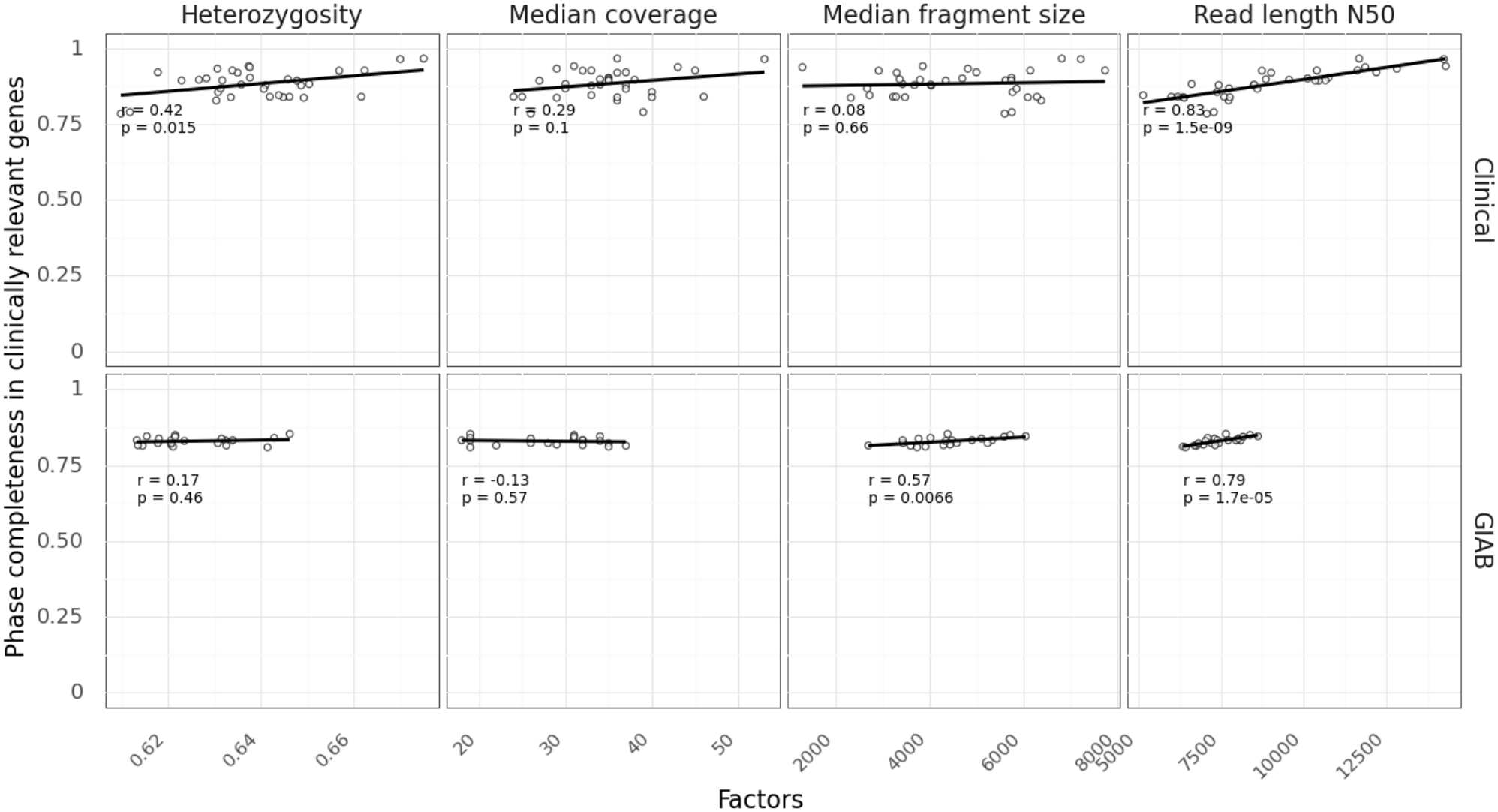
Associations between phase completeness and sequencing and variant characteristics. Scatter plots showing associations between phase completeness and sequencing and variant characteristics in clinically relevant genes across 34 clinical samples (top row) and 21 Genome in a Bottle (GIAB) replicates (bottom row). Each data point in the scatter plot represents an individual sample. There are 4 panels showing association of phase completeness with indicated metrics: heterozygosity, median coverage, median fragment size and read length N50. The x-axis in each panel represents the indicated metrics and is independently scaled to its observed range. Heterozygosity is expressed as the fraction of heterozygous variants, coverage as median sequencing depth (x), and median fragment size and read length N50 in base pairs (bp). The y-axis is shared across panels within each sample type to facilitate comparison. Pearson correlation coefficients (*r*) and corresponding *P-*values are shown in each panel to explain univariate association.

Univariate analysis showed that only read length N50 had a significant association with phase completeness in both clinical and GIAB samples, with heterozygosity additionally associated in clinical samples (r = 0.42, p = 0.015) (Figure 4). Multivariate linear regression showed that sequencing and variant characteristics jointly explained substantial variation in phase completeness (R² = 0.897, adjusted R² = 0.889; F(4,50) = 108.6, p < 0.001). Read length N50 was the strongest positive predictor (β = 0.0343, SE = 0.002, p < 0.001), followed by heterozygosity (β = 0.0158, SE = 0.002, p < 0.001) after adjustment for correlated sequencing features (Supplementary Table 5). Median coverage showed a small positive association (β = 0.0077, SE = 0.002, p = 0.001) in the multivariate analysis (Supplementary Table 5). Median fragment size was associated with phase completeness only in GIAB samples in the univariate analysis (Figure 4) and showed a small inverse association after adjustment (β = −0.0074, SE = 0.002, p = 0.002), likely reflecting collinearity with N50 and coverage. No significant coverage–fragment size interaction was observed (β = −0.0206, SE = 0.013,p = 0.119), lacking evidence that the effect of sequencing depth on phase completeness varied by fragment length (Supplementary Table 6).

Overall, phase completeness was primarily associated with read length N50 and heterozygosity, with limited independent contribution from coverage or fragment size. Importantly, phase completeness remained ≥75% even at the lowest median coverage and shortest fragment lengths, indicating robust haplotype reconstruction under less optimal sequencing conditions.

### Phasing of ClinVar Variants

Beyond clinically relevant genes, we assessed phasing of pathogenic and likely pathogenic ClinVar variants. Overall, 321,506 pathogenic and likely pathogenic ClinVar variant positions were assessed across both clinical datasets and GIAB replicates (Figure 5). At least ∼75% of ClinVar disease-causing variants were phased, with median phasing probabilities of ∼78% in GIAB and ∼85% in clinical samples. Some clinical samples reached ∼94% compared with ∼82% in GIAB, indicating improved phase resolution in real-world genomic data (Supplementary Table 8). Similar to genome-wide and clinically relevant gene phasing, variability was higher in clinical samples.

**Figure 5.**
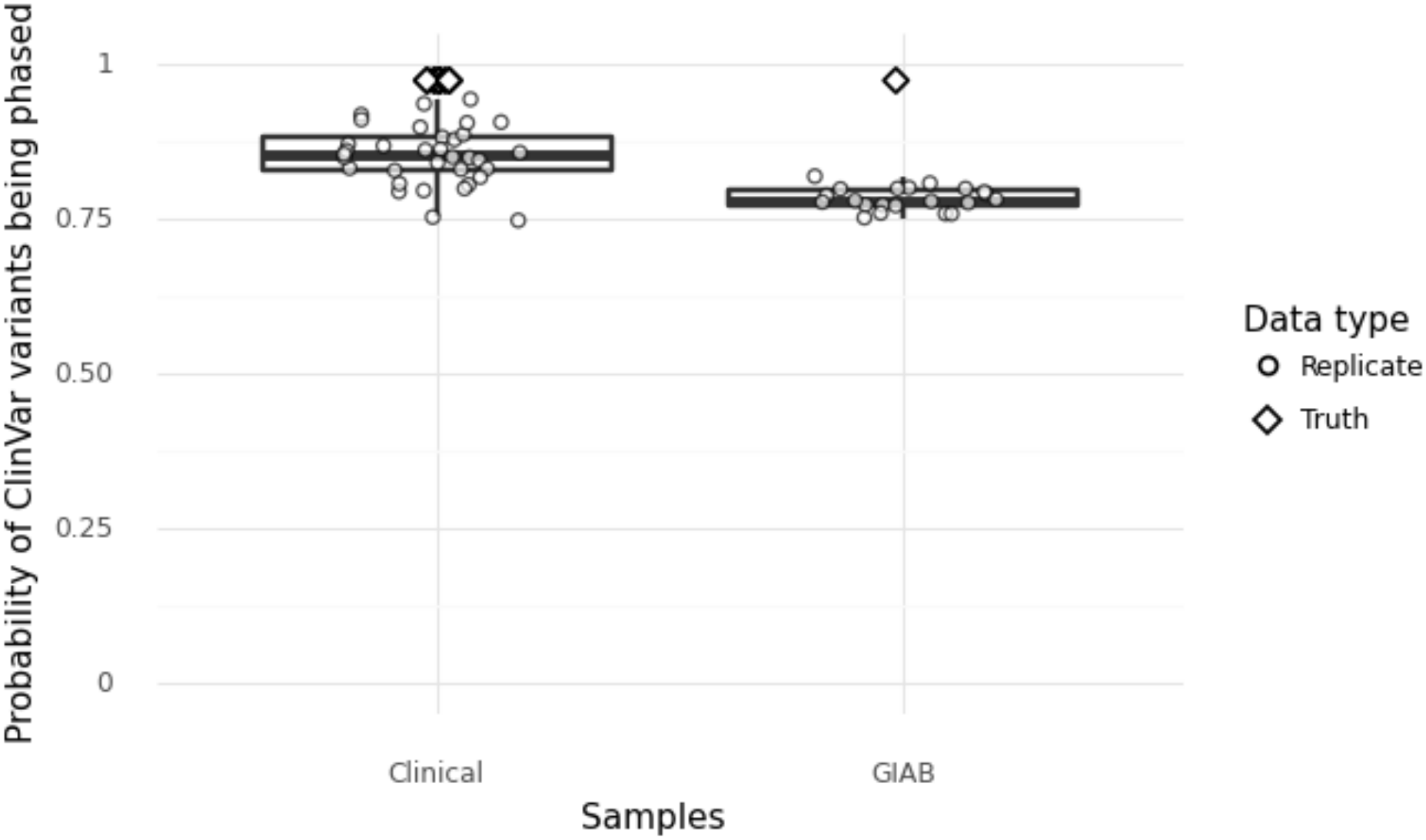
Phase probabilities of pathogenic and likely pathogenic ClinVar variants. Box plots show phasing probabilities for pathogenic and likely pathogenic variants annotated in ClinVar across 34 clinical samples and 21 Genome in a Bottle (GIAB) replicates. Each dot represents a replicate sample, and diamonds denote benchmark or trio-phased truth samples. Boxes represent the interquartile range, with the centre line indicating the median; whiskers extend to the most extreme observations within 1.5 × IQR. The dataset includes 10 trio-phased clinical truth samples and one HG002 benchmark truth sample. Clinical samples showed higher median phasing probabilities (∼0.85) than GIAB samples (∼0.78). Across all samples, at least ∼75% of ClinVar pathogenic and likely pathogenic variants were successfully phased.

Pairwise phasing probabilities were calculated for genes harbouring at least two ClinVar LP/P variants. We observe that in GIAB samples, a pair of variants in a gene have a pairwise phasing probability of 100% in at least 45% of pathogenic variant harbouring genes (Figure 6). We also found that 24 out of 34 clinical samples had at least 50% of genes with a pairwise phasing probability of 100% for (likely) pathogenic variant harbouring genes.

**Figure 6.**
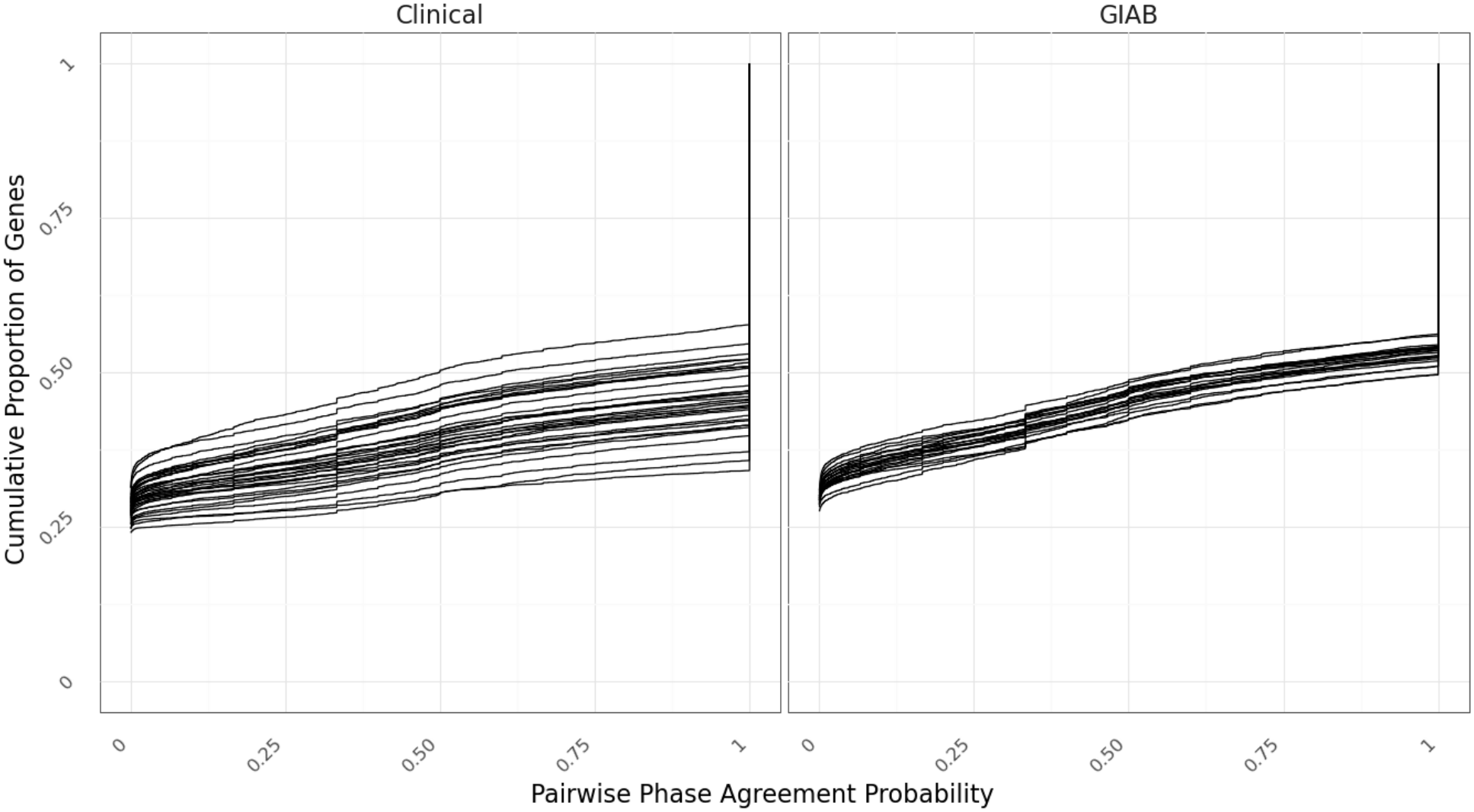
Distribution of pairwise phasing probabilities across ClinVar variants harbouring genes. Empirical cumulative distribution function (ECDF) plots show the cumulative proportion of genes with pairwise phasing probabilities ranging from 0 to 1. Each line represents an individual sample. The left panel shows 34 clinical samples and the right panel shows 21 Genome in a Bottle datasets (GIAB, including replicates). The x-axis represents the pairwise phasing probability between two variants within a gene, and the y-axis represents the cumulative proportion of genes. At *y* = 0.5, the corresponding x-axis value represents the median pairwise phasing probability across genes within each sample. In GIAB replicates, variant pairs had a pairwise phasing probability of 100% in at least 45% of pathogenic variant-harbouring genes; in 24 of 34 clinical samples this applied to at least 50% of genes.

## Discussion

We systematically evaluated ONT long-read sequencing for haplotype phasing across the autosomal genome and within clinically relevant regions. Using complementary accuracy metrics and orthogonal truth resources, we demonstrated that ONT long-read sequencing enables accurate, highly contiguous phasing, with performance primarily influenced by read length (N50) and heterozygosity. Importantly, a substantial proportion of clinically relevant genes and variants could be phased without modifying the DNA extraction or library preparation protocols routinely used in our clinically accredited laboratory, supporting the feasibility of ONT long-read sequencing phasing in routine diagnostic practice.

Genome-wide benchmarking against the GIAB HG002 reference demonstrated high phasing accuracy and was replicated in 10 clinical samples with trio-phased truth data. We also assessed phasing completeness across autosomes and clinically relevant genes, finding that most genes achieved substantial phased coverage. Concordant results between the GIAB and clinical cohorts indicate that the workflow performs consistently in both benchmark and real-world settings. Greater variability among clinical samples was largely explained by differences in read length N50 and heterozygosity, consistent with their strong influence on phasing completeness.

Read length N50 and heterozygosity were the primary determinants of phasing completeness, consistent with theoretical expectations and previous studies (12). Longer reads are more likely to span multiple heterozygous variants, enabling longer phase blocks, while higher heterozygosity provides more opportunities to establish haplotype linkage and improve phase continuity. Accuracy and completeness of long-read phasing also depend on the reference genome used for alignment, with the T2T-CHM13 reference reported to reduce phasing errors (9). However, T2T-CHM13 has not yet been widely adopted as a reference standard in clinical genomic workflows.

Accordingly, we used GRCh38 for read alignment and phasing in this study, while acknowledging that more advanced genome builds are likely to further improve phasing performance.

For clinical applications, we assessed whether disease-relevant variants could be phased. At least ∼75% of ClinVar known (likely) pathogenic variants were assigned to a haplotype, demonstrating the practical utility of long-read phasing in diagnostics. Among genes containing multiple ClinVar variants, many variant pairs could be phased, enabling cis/trans determination. The ability to phase variants using a single sequencing assay represents a significant advantage over short-read approaches, which often require statistical phasing or family-based data.

Our findings support the growing role of long-read sequencing in clinical genomics by demonstrating that it can provide accurate variant detection and haplotype resolution within a single assay. Importantly, specialised laboratory procedures that may hinder implementation and scalability, such as high-molecular weight DNA extraction, are not essential to obtain substantial phasing benefit. The ability to phase variants across clinically relevant genes enhances interpretability, particularly for conditions involving compound heterozygosity, allele-specific effects, or regulatory interactions.

In addition, the measurement of phased genomic coverage offers a practical metric for assessing whether a given sequencing dataset is sufficient for clinical phasing applications. This may be particularly relevant for laboratories seeking to implement long-read sequencing in diagnostic and screening workflows where parental samples are not routinely available. Genomic newborn screening for example, which is currently being evaluated in many major studies globally, essentially always sequences the newborn sample only. A consequent inability to resolve phase for variants in recessive genes both increases the interpretive burden (variants in *cis* cannot be filtered effectively) and leads to unnecessary follow-up to segregate variants in candidate high risk cases.

We note however that despite large regions of the genome being phase-able on singleton data alone, this should not be taken to argue against the value of trio sequencing, where data is available. Trio sequencing remains essential for the ascertainment of *de novo* variants, and parent-of-origin determination which may help phase variants beyond phase blocks and is important for interpretation in imprinted regions.

Several limitations should be considered when interpreting findings of this study. First, although both clinical and GIAB datasets were included, the number of samples utilised in this work remains relatively small, and further work with larger sample sets may unmask further biases or sub cohort-specific effects. Second, sequencing quality and variant characteristics were partially collinear, particularly for N50, coverage, and fragment size. Although we addressed this using multivariate regression and principal component analysis, residual collinearity may still influence coefficient stability and interpretation of conditional effects. Finally, both evaluation strategies for accuracy have inherent limitations. The anchor-based approach is dependent on an arbitrarily selected variant within each phase block, which may propagate local errors across the entire block and reduce sensitivity to internal switch errors. The majority-based assignment may also overestimate accuracy in fragmented blocks. The pairwise approach introduces non-independence between observations, as individual variants contribute to multiple pairwise comparisons, and may be biased toward regions with higher variant density. In addition, both methods assume high accuracy of the reference phasing, and residual errors in the truth set may influence performance estimates.

In summary, ONT long-read sequencing enables accurate and contiguous haplotype phasing across the genome and within clinically relevant regions. Phasing performance is primarily driven by read length N50 and heterozygosity, and a substantial proportion of clinically important variants can be phased, including variant pairs within the same gene. While it does not replace the benefits of segregation analysis via trio sequencing, it is a particularly valuable tool in situations where parental data is not available, or for resolution of complex scenarios such as structural variant phasing or *de-novo* variants in recessive genes.

## Code availability

All the scripts for analysis are available in the following repository: https://github.com/VCGS-Aus/PhasingAnalysisManuscript

## Data availability

All 21 Genome in a Bottle (13) sequencing datasets generated and analysed for this study are available from the European Nucleotide Archive under accession number:

PRJEB123930. The raw clinical genomic data generated and analysed in this study are not publicly available because they have not been approved for submission or public disclosure. Access to the data is restricted in accordance with applicable ethical, privacy, and institutional requirements.

All reference data was used from publicly available resources. The phased VCF and BAM files for the Genome in a Bottle (GIAB) HG002 sample used in this study as benchmark data is publicly available from the National Institute of Standards and Technology (NIST) GIAB repository: HG002 Phased VCF File, HG002 Phased BAM File.

Clinically relevant genes are obtained from the corresponding [Mendeliome](https://panelapp-aus.org/panels/137/) (v1.3795) and [Incidentalome](https://panelapp-aus.org/panels/126/) (v0.370) gene panels from PanelApp Australia (https://panelapp-aus.org/). Gene annotations from PanelApp gene panels were harmonized against GENCODE [v49] reference annotations. Pathogenic and likely pathogenic variant annotations used in this study were obtained from the publicly available ClinVar database [version clinvar_20260114]. The ClinVar dataset is available through the National Center for Biotechnology Information (NCBI) [ClinVar repository](https://ftp.ncbi.nlm.nih.gov/pub/clinvar/vcf_GRCh38/archive_2.0/2026/clinvar_20260114.vcf.gz).

## Ethics statement

This work has approval by the Royal Children’s Hospital Melbourne Human Research Ethics Committee (HREC 125558). Clinical data were generated during accredited laboratory validation and routine clinical testing; the HREC approved data analysis and publication without individual consent, as no additional samples or testing were required and results are published in aggregate or de-identified form. Reference samples are publicly available cell lines consented for public data release.

## Author Contributions

Conception and design: N.S., S.H., S.S. and S.L.

Nanopore sequencing: S.R. and D.S.

Sequencing data processing and implementation of pipeline: S.H. and S.S.

Analysis and interpretation of data: N.S., S.H. and S.L.

Writing and critical review of the manuscript: N.S., S.H., S.R., Z.S., S.S. and S.L.

## Acknowledgments

We would like to acknowledge the Oxford Nanopore Technologies team who substantially supported our efforts to establish long-read sequencing in our diagnostic laboratory with their extensive technical expertise.

