## Supplementary Figures and Tables for "Genome-wide phasing in routine diagnostic samples using long-read sequencing"

Corresponding author: Sebastian Lunke (Sebastian.lunke@vcgs.org.au)



**Summary:** Supplementary Figures 1–4 and Supplementary Tables 1–8 supporting the manuscript above: per-sample phasing accuracy, phase block distributions, summary statistics for phase completeness and ClinVar variant phasing, regression models and principal component analysis.


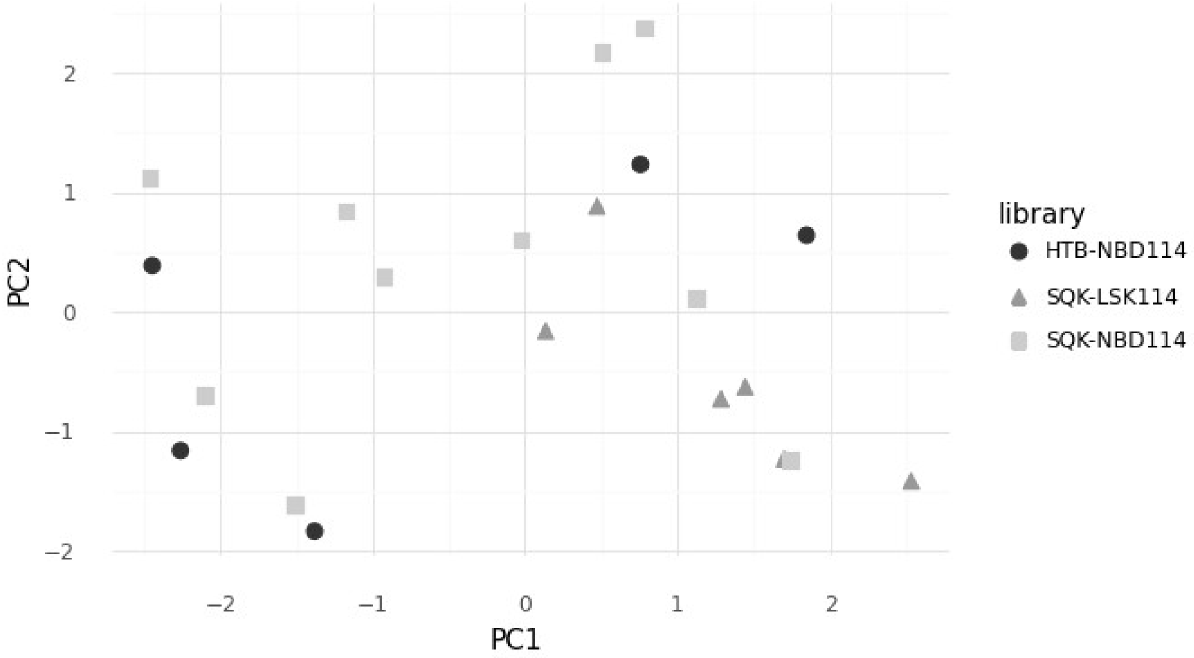


**Supplementary Figure 1 | Principal component analysis of sequencing and phasing metrics by library preparation.** PCA was performed using coverage, read length N50, total bases sequenced, and percentage of reads phased in autosomal genome. Each data point is a GIAB replicate coloured and shaped according to library preparation methods (1) Ligation sequencing using the SQK-LSK114 kit, (2) Native Barcoding using the SQK-NBD114.24 kit (SQK-NBD114), and (3) a modified High-Throughput Barcoding method utilizing the SQK-NBD114.24 kit (HTB-NBD114). Samples showed no apparent clustering according to library preparation, indicating no evident library preparation-associated effect on the measured sequencing and phasing characteristics.

| Sample | Truth data | Correctly phased variants | Total common phased variants with Truth data | Phasing accuracy |
| --- | --- | --- | --- | --- |
| HG002_replicate_1 | GIAB benchmark | 1,487,860 | 1,503,468 | 98.96% |
| HG002_replicate_2 | GIAB benchmark | 1,468,974 | 1,496,241 | 98.18% |
| HG002_replicate_3 | GIAB benchmark | 1,476,661 | 1,492,571 | 98.93% |
| HG002_replicate_4 | GIAB benchmark | 1,457,388 | 1,487,410 | 97.98% |
| HG002_replicate_5 | GIAB benchmark | 1,477,016 | 1,495,914 | 98.74% |
| HG002_replicate_1 | Trio-phased HG002 | 1,369,875 | 1,395,934 | 98.13% |
| HG002_replicate_2 | Trio-phased HG002 | 1,352,998 | 1,390,330 | 97.31% |
| HG002_replicate_3 | Trio-phased HG002 | 1,358,307 | 1,384,096 | 98.14% |
| HG002_replicate_4 | Trio-phased HG002 | 1,346,772 | 1,384,845 | 97.25% |
| HG002_replicate_5 | Trio-phased HG002 | 1,375,792 | 1,410,468 | 97.54% |
| Clinical_1 | Trio-phased clinical | 938,512 | 955,242 | 98.25% |
| Clinical_2 | Trio-phased clinical | 955,536 | 972,986 | 98.21% |
| Clinical_3 | Trio-phased clinical | 946,509 | 963,970 | 98.19% |
| Clinical_4 | Trio-phased clinical | 874,416 | 890,934 | 98.15% |
| Clinical_5 | Trio-phased clinical | 937,985 | 955,079 | 98.21% |
| Clinical_6 | Trio-phased clinical | 952,922 | 968,798 | 98.36% |
| Clinical_7 | Trio-phased clinical | 921,233 | 937,294 | 98.29% |
| Clinical_8 | Trio-phased clinical | 1,005,093 | 1,047,876 | 95.92% |
| Clinical_9 | Trio-phased clinical | 929,441 | 945,154 | 98.34% |
| Clinical_10 | Trio-phased clinical | 1,267,128 | 1,302,272 | 97.30% |

**Supplementary Table 1 |** Phasing accuracy for HG002 replicates and clinical samples. Accuracy was calculated as the proportion of correctly phased variants among total common phased variants shared with the corresponding truth dataset. Two independent truth datasets were used for HG002 replicates, while clinical samples were evaluated against their respective reference truth data generated using trio-phased short-read variants.

| Sample | Truth | Correctly phased pairs | Total pairs phased | Pairwise accuracy |
|---|---|---|---|---|
| HG002_replicate_1 | GIAB benchmark | 259,102,037 | 263,636,312 | 98.28% |
| HG002_replicate_2 | GIAB benchmark | 231,005,453 | 240,270,295 | 96.14% |
| HG002_replicate_3 | GIAB benchmark | 226,700,471 | 230,776,268 | 98.23% |
| HG002_replicate_4 | GIAB benchmark | 180,457,042 | 187,355,642 | 96.32% |
| HG002_replicate_5 | GIAB benchmark | 220,075,676 | 225,407,280 | 97.63% |
| HG002_replicate_1 | Trio-phased HG002 | 248,742,535 | 257,557,081 | 96.58% |
| HG002_replicate_2 | Trio-phased HG002 | 221,573,524 | 233,652,495 | 94.83% |
| HG002_replicate_3 | Trio-phased HG002 | 218,051,313 | 226,123,318 | 96.43% |
| HG002_replicate_4 | Trio-phased HG002 | 176,166,297 | 185,264,623 | 95.09% |
| HG002_replicate_5 | Trio-phased HG002 | 215,323,908 | 226,651,650 | 95.00% |
| Clinical_1 | Trio-phased clinical | 180,328,865 | 186,437,202 | 96.72% |
| Clinical_2 | Trio-phased clinical | 127,974,721 | 131,984,535 | 96.96% |
| Clinical_3 | Trio-phased clinical | 157,631,409 | 163,268,210 | 96.55% |
| Clinical_4 | Trio-phased clinical | 99,383,769 | 102,846,885 | 96.63% |
| Clinical_5 | Trio-phased clinical | 208,754,761 | 217,350,384 | 96.05% |
| Clinical_6 | Trio-phased clinical | 181,710,070 | 188,216,670 | 96.54% |
| Clinical_7 | Trio-phased clinical | 166,816,455 | 172,802,345 | 96.54% |
| Clinical_8 | Trio-phased clinical | 312,125,840 | 343,091,655 | 90.97% |
| Clinical_9 | Trio-phased clinical | 168,631,969 | 174,076,285 | 96.87% |
| Clinical_10 | Trio-phased clinical | 547,129,528 | 582,987,213 | 93.85% |

**Supplementary Table 2 |** Pairwise phasing accuracy for HG002 replicates and clinical samples. Correct pairs indicate the number of variant pairs with concordant relative haplotype assignments as the truth set, and Pairwise accuracy is the proportion of correct pairs among all comparable variant pairs. Two independent truth datasets were used for HG002 replicates, while clinical samples were evaluated against their respective reference truth data generated using trio-phased short-read variants.

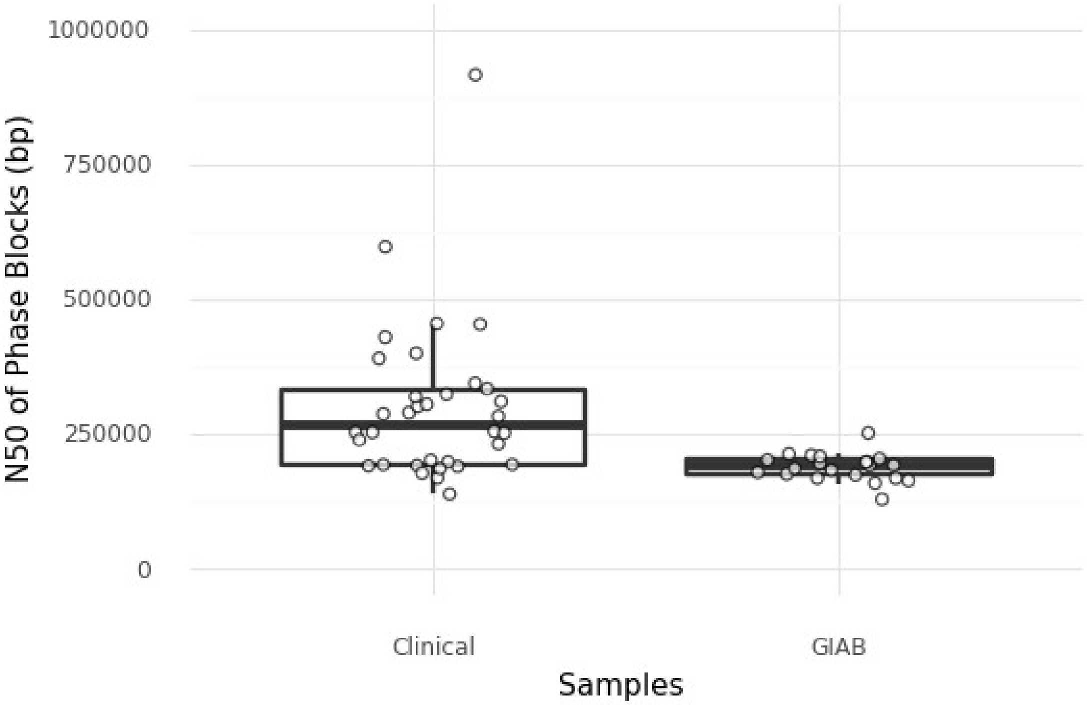


**Supplementary Figure 2 |** Distribution of phase block N50 in autosomal genome across clinical samples and GIAB replicates. Higher phase block N50 values indicate greater phasing contiguity. GIAB replicates showed a narrow distribution with lower median N50 values compared to clinical samples, whereas clinical samples exhibited greater variability, with a wider interquartile range and several samples achieving markedly higher N50 values.

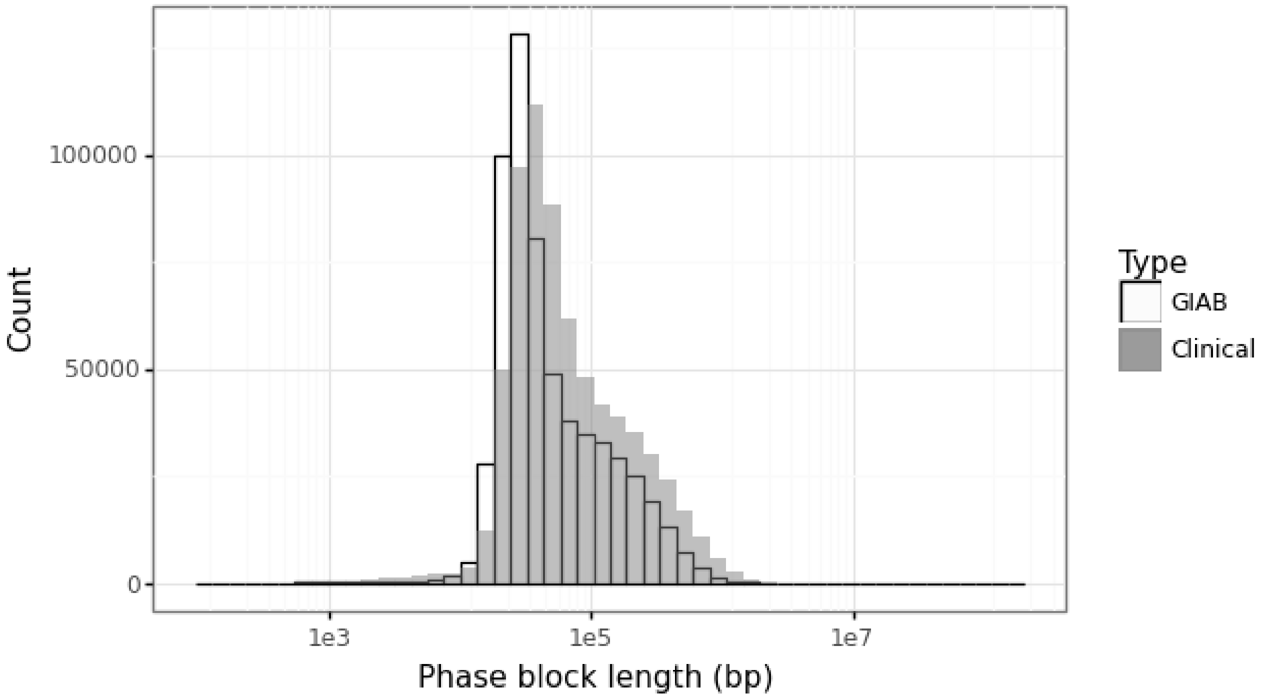


**Supplementary Figure 3 |** Distribution of phase block lengths in autosomal genome of 21 GIAB replicates and 34 clinical samples. Histograms show the frequency of phase blocks across length intervals. The distribution for clinical samples is shifted toward longer phase blocks compared with GIAB replicates, indicating greater phasing contiguity in a subset of clinical samples.

| Sample Type | n | Mean ± SD | Median (IQR) | Range |
| --- | --- | --- | --- | --- |
| Clinical | 34 | 0.85 ± 0.04 | 0.86 (0.82–0.89) | 0.76–0.92 |
| GIAB | 21 | 0.81 ± 0.02 | 0.81 (0.80–0.82) | 0.78–0.84 |

**Supplementary Table 3 |** Summary statistics of proportion of autosomal genome phased in Clinical and GIAB samples

| Sample Type | n | Mean ± SD | Median (IQR) | Range |
| --- | --- | --- | --- | --- |
| Clinical | 34 | 0.88 ± 0.05 | 0.89 (0.84–0.92) | 0.78–0.97 |
| GIAB | 21 | 0.83 ± 0.01 | 0.83 (0.82–0.84) | 0.81–0.85 |

**Supplementary Table 4 |** Summary statistics of phase completeness in clinically relevant genes (genes from Mendeliome and Incidentalome gene panels from PanelApp Australia) in Clinical and GIAB samples

| **Predictor** | **Coefficient ($\beta$)** | **Std. Error** | **t value** | **p-value** | **95% CI** |
| --- | --- | --- | --- | --- | --- |
| Intercept | 0.8631 | 0.002 | 425.57 | <0.001 | 0.859 to 0.867 |
| Read length N50 | 0.0343 | 0.002 | 14.44 | <0.001 | 0.029 to 0.039 |
| Median fragment size | -0.0074 | 0.002 | -3.29 | 0.002 | -0.012 to -0.003 |
| Median coverage | 0.0077 | 0.002 | 3.47 | 0.001 | 0.003 to 0.012 |
| Heterozygosity | 0.0158 | 0.002 | 7.49 | <0.001 | 0.012 to 0.020 |

$R^2 = 0.897$, adjusted $R^2 = 0.889$, $F(4,50) = 108.6$, $p < 0.001$.

**Supplementary Table 5 |** Ordinary least squares regression model 1 evaluating the independent associations of predictor variables read length N50, median fragment size, median coverage and heterozygosity with phase completeness in GIAB and clinical samples (n = 55).

| **Predictor** | **Coefficient ($\beta$)** | **Std. Error** | **t value** | **p-value** | **95% CI** |
| --- | --- | --- | --- | --- | --- |
| Intercept | 0.8631 | 0.002 | 431.99 | <0.001 | 0.859 to 0.867 |
| Read length N50 | 0.0343 | 0.002 | 14.69 | <0.001 | 0.030 to 0.039 |
| Median fragment size | 0.0079 | 0.010 | 0.80 | 0.429 | -0.012 to 0.028 |
| Median coverage | 0.0174 | 0.007 | 2.68 | 0.010 | 0.004 to 0.031 |
| Heterozygosity | 0.0169 | 0.002 | 7.73 | <0.001 | 0.013 to 0.021 |
| Coverage × Fragment size | -0.0206 | 0.013 | -1.59 | 0.119 | -0.047 to 0.005 |

$R^2 = 0.902$, adjusted $R^2 = 0.892$, $F(5, 49) = 90.04$, $p < 0.001$.

**Supplementary Table 6 |** Ordinary least squares regression model 2 evaluating the independent associations of predictor variables read length N50, median fragment size, median coverage and heterozygosity and the median coverage-fragment length interaction term with phase completeness in GIAB and clinical samples (n = 55).

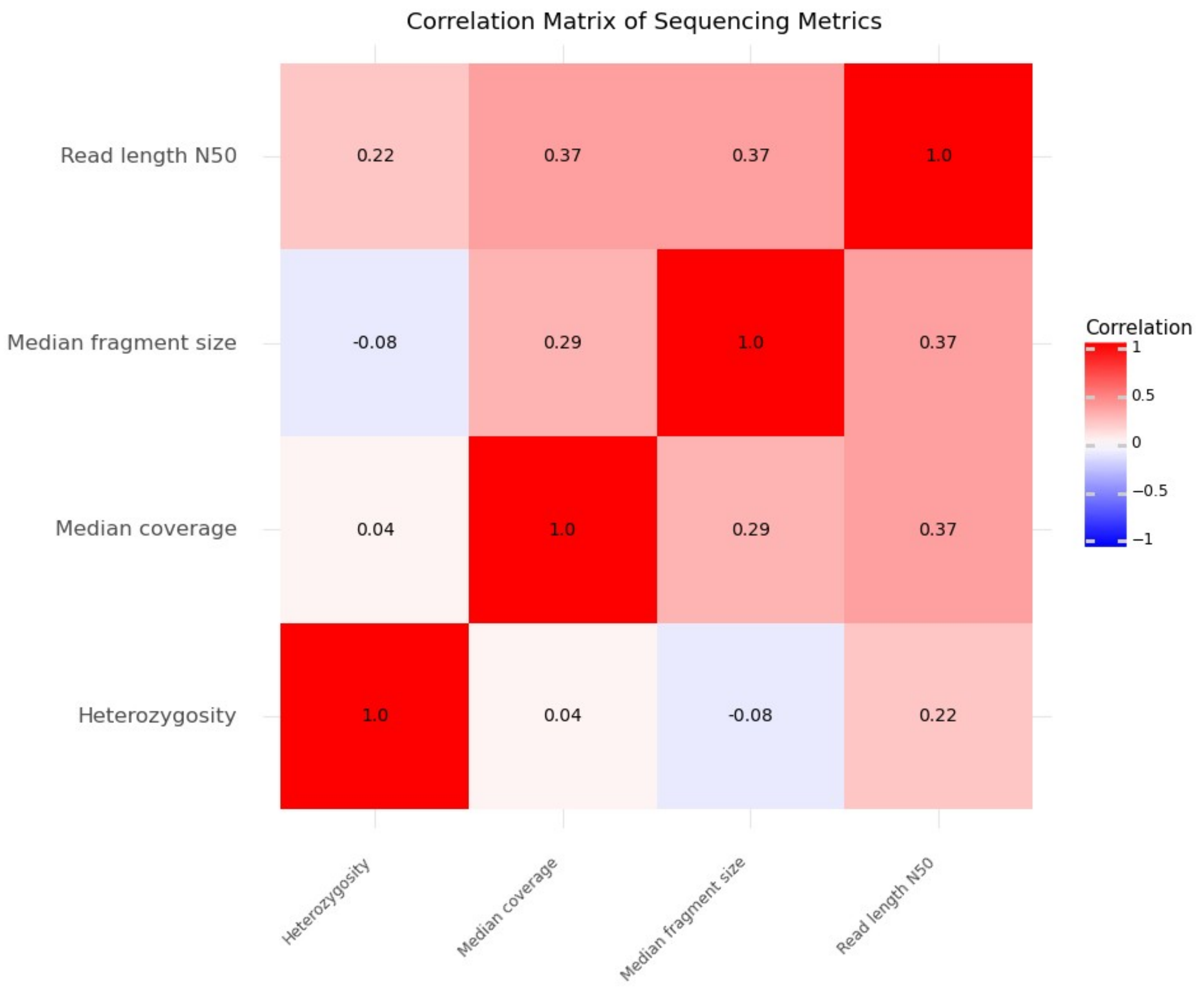


**Supplementary Figure 4 |** Correlation structure among predictor variables in the ordinary least squares regression model 1. The heatmap displays Pearson correlation coefficients between predictor variables, including read length N50, median fragment size, median coverage and heterozygosity.

| **Variable** | **PC1** | **PC2** | **PC3** |
| --- | --- | --- | --- |
| Read length N50 | 0.621 | 0.187 | -0.175 |
| Fragment size | 0.529 | -0.399 | -0.575 |
| Coverage | 0.553 | -0.097 | 0.788 |
| Heterozygosity | 0.167 | 0.892 | -0.135 |
| **Explained variance** | **0.427** | **0.270** | **0.175** |

**Supplementary Table 7 |** The table reports the first three principal components generated from the predictor variables included in the ordinary least squares regression model 1: read length N50, median fragment size, median coverage, and heterozygosity. Together these principal components explain 87.1% of the total variance.

| Sample Type | n | Mean ± SD | Median (IQR) | Range |
| --- | --- | --- | --- | --- |
| Clinical | 34 | 0.85 ± 0.05 | 0.85 (0.83–0.88) | 0.75–0.94 |
| GIAB | 21 | 0.78 ± 0.02 | 0.78 (0.77–0.80) | 0.75–0.82 |

**Supplementary Table 8 |** Summary statistics for the probability of ClinVar pathogenic and likely pathogenic variants being phased in clinical and GIAB samples.
